# Randomized Open-Label Comparative Clinical Study on Management of Depression by Ayurveda and Yoga as Auxiliary Therapies in Combination with Conventional Treatment: A Study Protocol

**DOI:** 10.64898/2026.12.27.26371562

**Authors:** Dipsundar Sahu, Manabendra Makhal, Prasanta Kumar Roy, Pritha Mukhopadhyay, Abhijit Ghosh, Ranjit Ekka, Renu Singh, Rakesh Rana, B.C.S Rao, G. Babu, Subhash Sharma, Sagarika Mukhopadhaya, Srijoni Podder, Jagriti Patra, Srikanth Narayanam, Rabinarayan Acharya

## Abstract

Depression is a prevalent disorder contributing substantially to the global disease burden, posing significant challenges to healthcare delivery, resource utilization, and long-term health outcomes. Despite advances in pharmacotherapy, many patients fail to achieve complete remission, while issues of accessibility, affordability, and adherence remain significant barriers, particularly in low- and middle-income countries. Consequently, integrative approaches incorporating Ayurveda and Yoga have gained increasing attention for their potential to address both the psychological and somatic dimensions of depression in a holistic and accessible manner.

**Methods:** This study is designed as a 180-day, randomized, open-label, comparative clinical trial evaluating an integrative treatment approach for mild-to-moderate depression. A total of 80 participants aged 18–60 years, diagnosed with depression according to ICD-10 criteria and having a Hamilton Depression Rating Scale (HAM-D) score of ≥20, will be enrolled. Participants will be randomized to receive either an integrative intervention comprising Ayurvedic therapies (*Shirodhara* and *Abhyanga*), structured Yoga sessions, Cognitive Behavioral Therapy (CBT), and standard antidepressant treatment, or CBT alone with standard antidepressant treatment. The primary endpoint is the change in HAM-D score from baseline. Secondary endpoints include quality of life, assessed using the WHOQOL-BREF; treatment adherence; and the safety and tolerability of the interventions.

**Discussion:** Depression remains a major public health challenge, with many patients experiencing suboptimal outcomes despite standard treatment. Integration of Ayurvedic therapies and Yoga with CBT and conventional pharmacotherapy offers a holistic approach to improve symptom control, quality of life, and treatment adherence. If proven effective and safe, this model could support the validation of the Ayurveda treatment modality within a cultural context and contribute to the development and scale-up of solutions for mental health problems in resource-poor settings.

**Clinical Trial Registration:** CTRI/2024/09/074452. Registered 26 September 2024

## Introduction

Depression is a leading global public health concern and accounts for the largest proportion of Disability-Adjusted Life Years (DALYs) in the world, with 36.24 %, and affects one in every five people in their lifetime ^[1]^. The multifactorial etiology leads to altered intersocial behavior, affecting work productivity and diminishing overall quality of life. As one of the leading contributors, Depression affects approximately 280 million people worldwide and accounts for 700,000 suicides annually ^[2]^. The burden is especially noticeable in low- and middle-income nations, where treatment gaps and restricted access to mental health services worsen disease outcomes. In India, depressive disorders account for one-third of the mental disorder-related DALYs, with a much greater impact on females than males, particularly high prevalence in states including West Bengal, Odisha, and Maharashtra ^[3]^. The current evidence-based therapeutic guidelines advocate Pharmacotherapy and Cognitive Behavioural Therapy (CBT) as first-line treatments for depression. However, the remission in almost half of the patients after initial therapy, with partial symptom improvement, is a limitation to be addressed, along with adverse drug effects, financial constraints, and limited access to trained medical professionals ^[4]^.

The mental disorders and their classification is scattered in Ayurveda and *Vishada* (depression) as a *Vatananatamaja vyadhi* (a type of disorder caused by *Vata*)^[5]^. Depression is attributed to the imbalance of *Doshas* (body humors) due to various dietary, behavioral, and psychosocial factors. The management principles aim at attaining the doshic equilibrium through therapeutic procedures and counselling ^[6,7]^ Ayurveda and Yoga offer complementary approaches addressing the mind-body continuum and are culturally embedded in the Indian context. *Shirodhara* (medicated oil dipping) and *Abhyanga* (massage) are two commonly employed procedures in the management of depression. Preliminary studies have shown that *Shirodhara* (medicated oil dipping) and *Abhyanga* (massage) modulate the hypothalamic-pituitary-adrenal (HPA) axis, reduce cortisol levels, and improve autonomic parameters ^[8,9]^. Yoga (Asanas, Pranayama, and Dhyana) is associated with reduced sympathetic arousal, increased GABA, decreased cortisol and inflammatory markers, and improvement in depressive symptoms across multiple randomized controlled trials ^[10,11,12]^. However, there is a lack of rigorous evaluation of the combination of Ayurveda, Yoga, and CBT alongside conventional pharmacotherapy in a single randomized controlled design with CBT and conventional antidepressant therapy as a comparator. This design allows for the estimation of the effects of adding Ayurvedic therapies and Yoga to an already evidence-based treatment and may pave the way for a more beneficial integrative treatment module for depression.

## Objectives

The study aims to compare the efficacy of traditional care (CBT and medication) to an integrated intervention (Ayurveda, yoga, CBT, and conventional pharmacotherapy) in lowering depressive symptoms in individuals with moderate depression over a 180-day period, as measured by the HDRS-17. The Clinical Global Impression (CGI) scale is used to measure global clinical improvement, while the WHOQOL-BREF is used to measure quality of life.

## Methods

### Study Design and Setting

This planned study will be a randomized, controlled, open-label, comparative, prospective clinical trial designed to evaluate the efficacy of multimodal integrative intervention design, including Ayurveda therapies and Yoga, in addition to conventional therapy for moderate depression over 180 days, in a parallel-group design with two interventions in a tertiary care center in Kolkata. The study will be conducted in collaboration with a tertiary care center for psychiatric disorders. Patients will be recruited through referrals from the outpatient psychiatry clinic, and will receive adequate psychiatric supervision to safely continue their conventional pharmacotherapy. After obtaining signed informed consent, eligible participants will be randomized in a 1:1 ratio to either the Integrative group or the control group. This study is designed per the standard guidelines of Good Clinical Practice (GCP) following the internationally accepted ethical standards. This study has been approved by the Institutional Ethics Committee (F.No. EC-CNMC/2024/524, dated 08.06.2024) and registered in CTRI (CTRI/2024/09/074452, registered 26 September 2024) prospectively.

**Figure 1.**
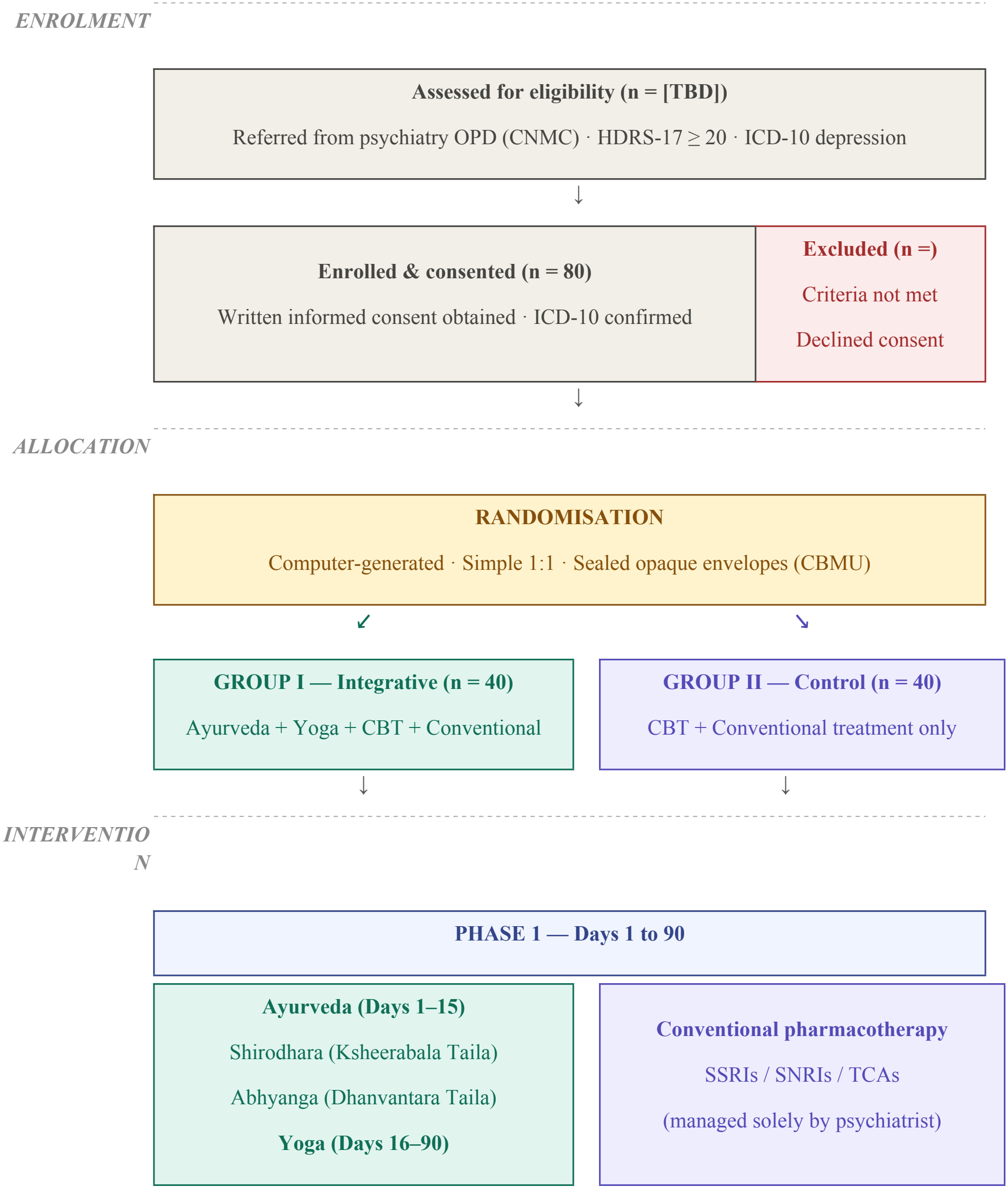
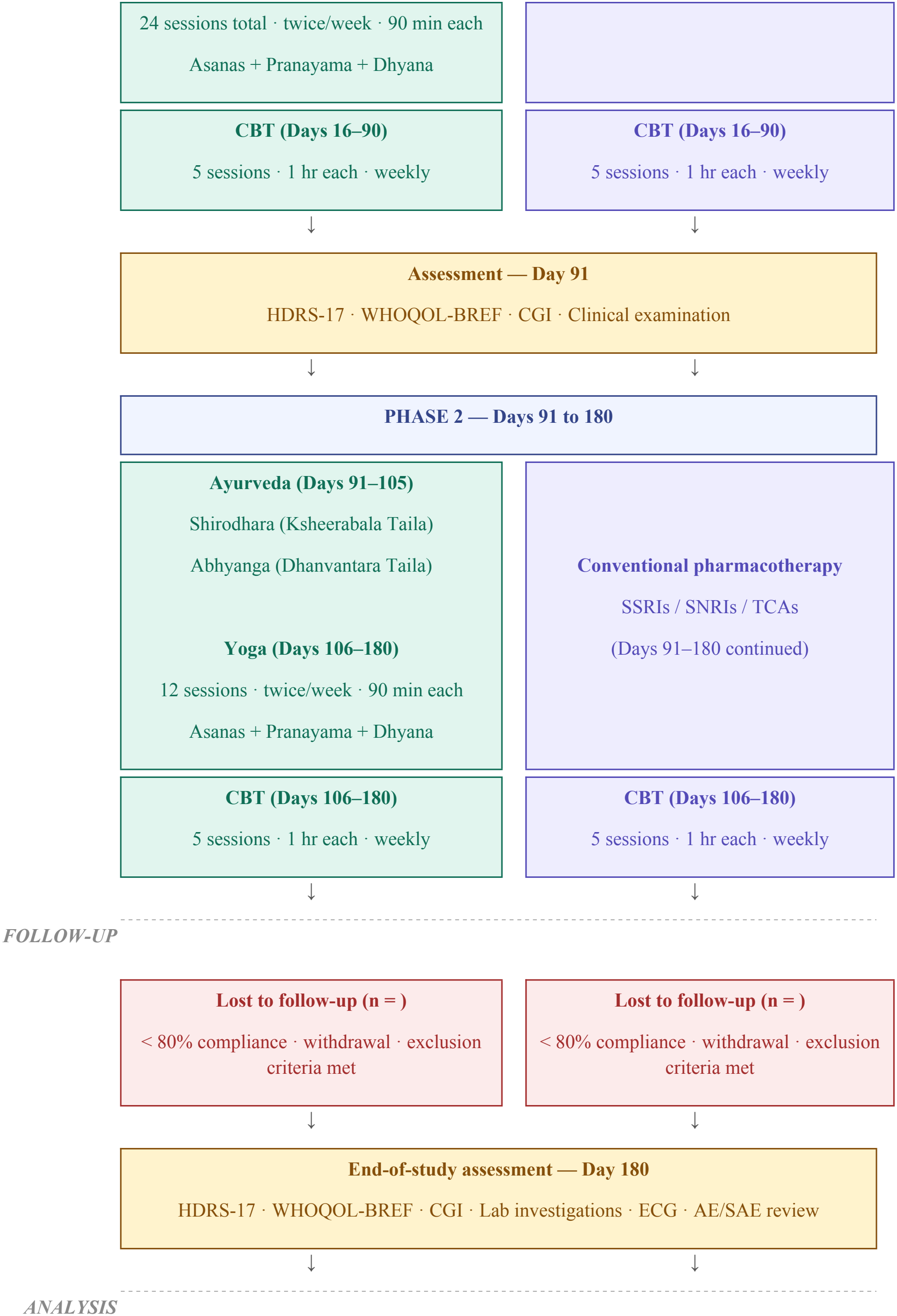
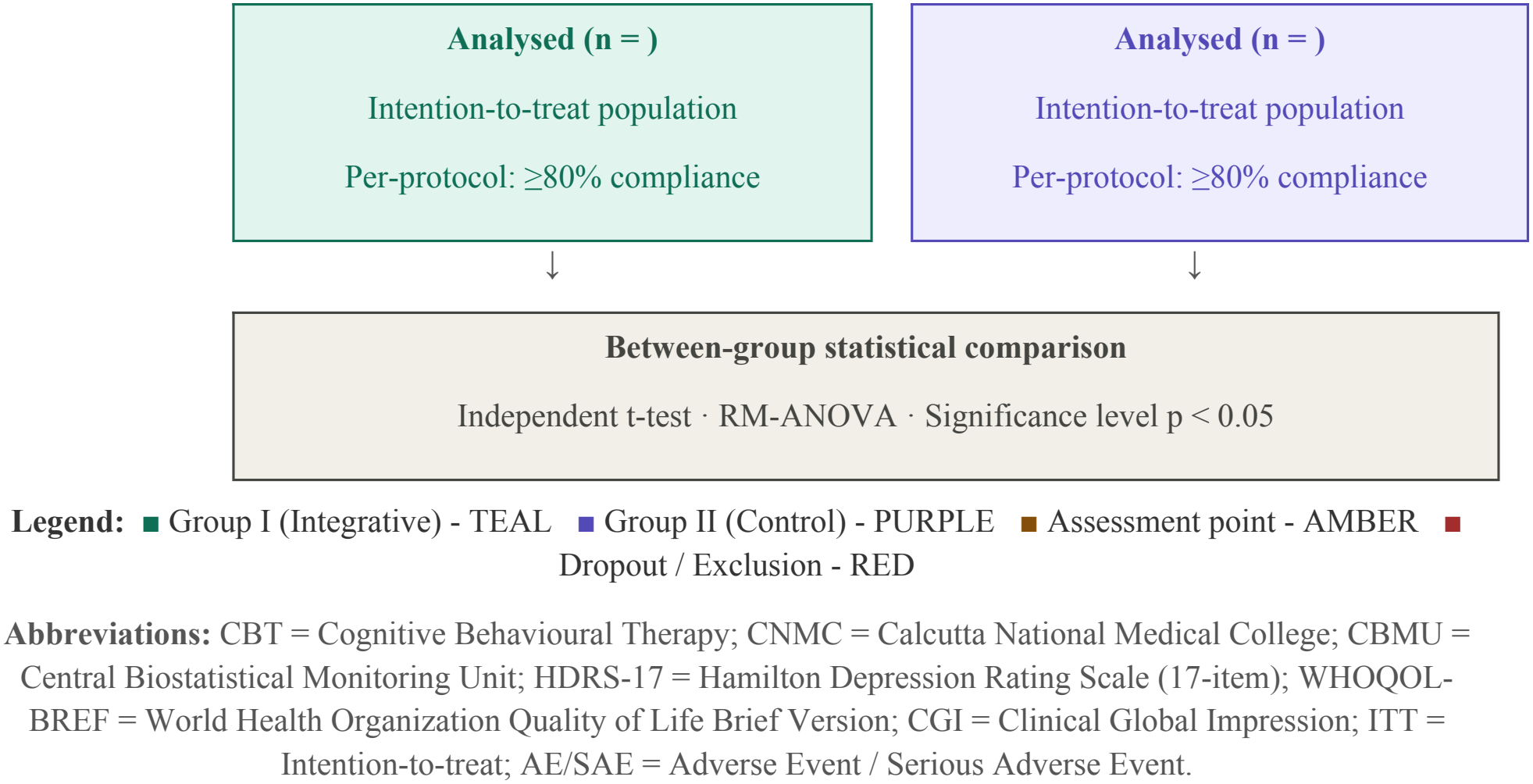
CONSORT flow diagram illustrating participant enrolment, randomization, intervention phases, and analysis.

### Eligibility criteria

#### Inclusion Criteria

Adults aged 18–60 years of either gender with a confirmed ICD-10 diagnosis of depression, a depressive episode of at least 60 days’ duration, and a HAM-D score ≥20 at enrolment will be eligible for inclusion. Participants must be willing to participate in the study and provide written informed consent.

Participants with any significant uncontrolled medical illness, including hypertension (>160/100 mmHg), poorly controlled diabetes (HbA1c >8.0%), or clinically significant hepatic or renal impairment will be excluded. Individuals with other neurological disorders such as stroke, seizure disorders, or transient ischemic attacks, as well as those with psychiatric comorbidities including schizophrenia, bipolar disorder, obsessive-compulsive disorder, or post-traumatic stress disorder, will also be excluded. History of illicit substance use, moderate-to-severe alcohol dependence, current suicidal ideation or previous suicide attempts, developmental disorders (e.g., autism spectrum disorder or attention-deficit/hyperactivity disorder), pregnancy or lactation, participation in another clinical trial within the preceding six months, and known hypersensitivity to any study intervention are the additional exclusion criteria.

### InterventionFramework

#### Group I – Integrative Intervention (n = 40)

Group I receives CBT and conventional antidepressant plus Ayurvedic therapies and structured Yoga sessions as per the following schedule

#### Ayurvedic Interventions (Days 1–15 and Days 91–105; total 30 sessions each)

| **Parameter** | ***Shirodhara*** | ***Abhyanga*** |
|---|---|---|
| Medicinal oil | *Ksheerabala Taila* (AFI Part I, p.132) | *Dhanvantara Taila* (AFI Part I, p.108, 8:32) |
| Dose | 450 ml per session | 50 ml per session |
| Route | External; continuous stream over forehead | External; whole-body massage |
| Duration | 45–90 minutes daily | 45 minutes daily |
| Timing | Afternoon | Afternoon (4:30 PM) |
| Phases | Days 1–15 and Days 91–105 | Days 1–15 and Days 91–105 |

*Shirodhara* involves a continuous medicated oil stream over the forehead (*Ajna chakra* region), which is hypothesised to modulate the HPA axis, reduce sympathetic activity, and lower cortisol. *Abhyanga* is a full-body therapeutic oil massage believed to activate mechanoreceptors, reduce muscle tension, and support emotional regulation through somatosensory pathways. The procedures will be conducted as per the standard SOP.

#### Yoga Intervention (Days 16–90 and Days 106–180; 24 sessions total)

Yoga sessions will be conducted twice weekly (12 sessions per phase), each lasting 90 minutes, under the supervision of trained instructors. The Yoga module has been validated in Indian psychiatric outpatient populations (Naveen et al., Indian J Psychiatry, 2013).

| **Component** | **Elements** | **Duration** |
|---|---|---|
| Warm-up *(Sithilikarana Vyayama)* | Preparatory loosening exercises | 5 min |
| *Surya Namaskar* | 4 rounds | 10 min |
| *Asanas* | *Ardha Chakrasana, Ushtrasana, Paschimottanasana, Bhujangasana, Pavanamuktasana, Viparitakarani, Savasana* | ~25 min |
| *Pranayama* | *Kapalabhati, Suryanuloma Viloma, Nadi Shodhana, Ujjayi, Bhastrika, Pranava Japa* (OM chanting) | ~20 min |
| *Dhyana* (Meditation) | Breath awareness → Body scan → Metta Bhavana (Loving-kindness) | 30 min |
| Yogic counselling / Q&A | Patient queries and motivational support | 5–20 min |

#### Cognitive Behavioural Therapy (CBT; Days 16–90 and Days 106–180)

CBT will be delivered in 10 structured individual sessions of 2 hours each (5 sessions per phase, approximately weekly), for both groups. Sessions follow a standardised protocol covering: psychoeducation on depression, cognitive restructuring (ABCD model), thought monitoring, behavioural activation, pleasant activities scheduling, mindfulness exercises, coping skills development, and relapse prevention.

#### Group II – Control (n = 40)

Participants in Group II will receive CBT (10 sessions as above) plus conventional antidepressant pharmacotherapy prescribed and managed exclusively by the collaborating psychiatrist, independent of the study protocol.

### Withdrawal Criteria

Participants will be withdrawn from the study in the event of a serious adverse event (SAE), irrespective of its causal relationship to the study intervention, or upon occurrence of an adverse drug reaction requiring discontinuation of the trial treatment. Participants will also be withdrawn from the study for voluntary withdrawal of consent, violation of eligibility criteria, or treatment compliance below 80%.

### Concomitant Medication

Concomitant medications will be minimized for all trial participants. Participants must report any illnesses or symptoms that occur during the study, as well as any treatments they receive. The investigator will document all concomitant medications in the case report form (CRF).

### Outcomes measures

The primary outcome of the study is the change in Hamilton Depression Rating Scale (HAM-D) scores from baseline to Day 180.

Secondary outcomes encompass a broader assessment of participant wellbeing and treatment response. Quality of life will be measured using the WHOQOL-BREF tool (World Health Organization, Quality of Life–Brief version)on Baseline, Day 91, 120, and 180. Overall clinical improvement will be monitored using the Clinical Global Impression (CGI) scale at Baseline, during follow-up, and at Day 180.

### Patient Timeline

All selected participants in this study will undergo assessments at baseline, after Ayurveda therapies (Day 15), Days 30,60,90,105, 120 and at the end of the trial i.e.on day 180. The laboratory investigations and the evaluation of the assessment parameters will be done at baseline and at the end of the trials.

**Table 1:**
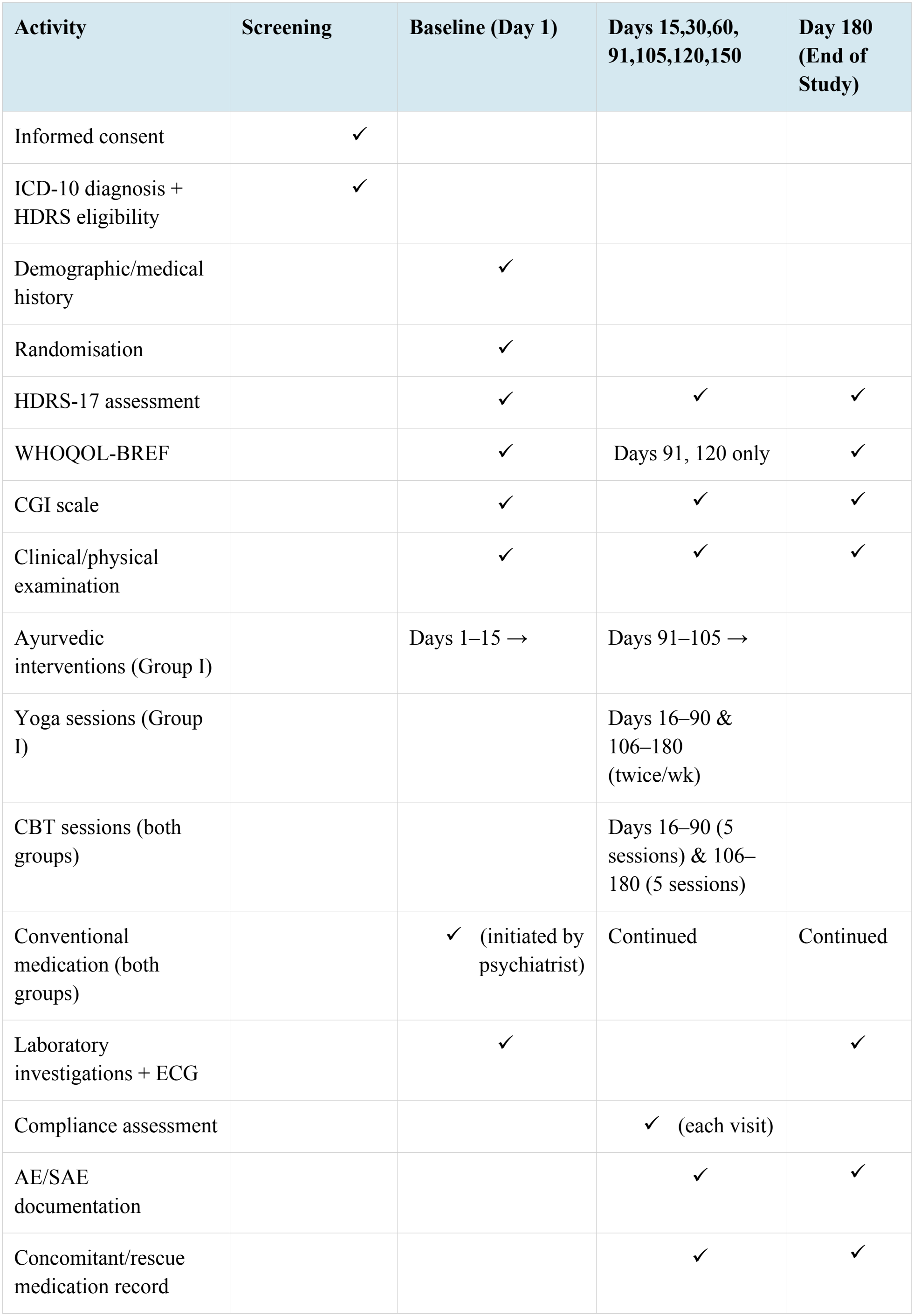
Study Schedule.

| **Activity** | **Screening** | **Baseline (Day 1)** | **Days 15,30,60, 91,105,120,150** | **Day 180 (End of Study)** |
|---|---|---|---|---|
| Informed consent | ✓ |  |  |  |
| ICD-10 diagnosis + HDRS eligibility | ✓ |  |  |  |
| Demographic/medical history |  | ✓ |  |  |
| Randomisation |  | ✓ |  |  |
| HDRS-17 assessment |  | ✓ | ✓ | ✓ |
| WHOQOL-BREF |  | ✓ | Days 91, 120 only | ✓ |
| CGI scale |  | ✓ | ✓ | ✓ |
| Clinical/physical examination |  | ✓ | ✓ | ✓ |
| Ayurvedic interventions (Group I) |  | Days 1–15 → | Days 91–105 → |  |
| Yoga sessions (Group I) |  |  | Days 16–90 & 106–180 (twice/wk) |  |
| CBT sessions (both groups) |  |  | Days 16–90 (5 sessions) & 106–180 (5 sessions) |  |
| Conventional medication (both groups) |  | ✓ (initiated by psychiatrist) | Continued | Continued |
| Laboratory investigations + ECG |  | ✓ |  | ✓ |
| Compliance assessment |  |  | ✓ (each visit) |  |
| AE/SAE documentation |  |  | ✓ | ✓ |
| Concomitant/rescue medication record |  |  | ✓ | ✓ |

### Sample Size Determination

The sample size was estimated based on earlier clinical evidences available. For a 5% limit of error and a 95% confidence level, with a population prevalence of depression of 4.5% (National Family Health Survey-3), the initial sample size would be 385 to draw population inferences. However, being a pilot study, it will be powered to detect a 10 point difference, the minimal clinically significant difference, with 80% power. Assuming pooled standard deviation of 20 and α=0.05, at least 30 participants per group are required. To account for attrition, the final sample size is set at 80 participants (40 per group).

### Recruitment

Participants will be recruited through referral from the collaborating outpatient psychiatry clinic based on the eligibility criteria, and screening will be performed at the study center. The total recruitment period is 18 months.

## Methods: Assignment of Intervention

### Randomization and Allocation

Eligible participants will be randomized in 1:1 ratio to receive either the integrative protocol or the conventional treatment using a computer-generated randomization sequence by an independent biostatistics unit at the Central Council for Research in Ayurvedic Sciences (CCRAS) headquarters using the SPSS statistical software (SPSS Inc., Chicago, IL, USA, version 26). The randomization schedule will not be accessible to study personnel. Allocation will be implemented via a sealed opaque envelope system, prepared and maintained by the CBMU. Each envelope will be sequentially numbered and opened only after the participant has been confirmed eligible and has provided informed consent.

Due to the nature of the interventions, blinding is not feasible, and the study will therefore follow an open-label design. However, outcome assessments will be conducted using standardized instruments to reduce measurement bias.

### Data Collection, Management, and Analysis

#### Data Collection and management

Data will be collected using standardized Case Report Forms (CRFs) and an e-CRF that was approved by the institutional ethics committee. All participants will be assigned an enrollment number, which will be recorded. Consent forms and CRFs will be stored in locked cupboards, and electronic databases will be password-protected. The data will be entered accurately, will be accessible to study personnel during and after the study, and will be available to sponsors and monitors for auditing as and when required. Proper documentation will be done to ensure its accurate interpretation and verification. Confidentiality of the participants would be maintained during the entire trial, and the data in the electronic databases would be password-protected with access only to the investigators.

### Statistical Analysis Plan

Continuous variables will be summarized as mean ± standard deviation, and categorical variables as counts and percentages. Baseline and follow-up clinical, quality-of-life, and laboratory outcomes will be assessed with appropriate univariate and multivariate statistical techniques. Between-group differences will be evaluated with independent-sample tests, within-group changes with paired tests, and time-dependent effects with repeated-measures ANOVA. Statistical significance will be defined as p<0.05*p*<0.05. Analyses will follow an intention-to-treat principle to address missing data and participant withdrawals.

### Data monitoring

The trial sponsor and coordinating center is CCRAS. A monitoring committee appointed by CCRAS—composed of domain experts and a biostatistician—will conduct regular site visits to ensure adherence to Good Clinical Practice and the study protocol.

### Harms

All adverse events (AEs) and serious adverse events (SAEs) occurring during the study will be documented in the case report forms (CRFs). Any SAE considered related to the study intervention will be reported promptly to the Institutional Ethics Committee (IEC) in accordance with applicable regulatory requirements. The relationship of an event to the study intervention will be assessed by the investigator based on temporal association, clinical evaluation, and the presence of alternative explanations. Participants requiring additional medical care during the study will be referred for appropriate management without delay.

### Protocol Deviations

The study will be conducted in accordance with the approved protocol. Any protocol deviation, including unplanned modifications to interventions, assessments, data collection procedures, or statistical analyses, will be documented with justification and reported to the sponsor and IEC at the earliest opportunity. Any protocol amendments deemed necessary during the course of the study will be implemented only after obtaining IEC approval as per established procedures.

### Ethics and Dissemination

The study will be conducted in accordance with the ethical principles outlined in the Declaration of Helsinki, the Indian Council of Medical Research (ICMR) National Ethical Guidelines for Biomedical and Health Research Involving Human Participants (2017), and the CCRAS Research Policy. The study protocol, participant information sheet, and informed consent form have received approval from the Institutional Ethics Committee. Written informed consent will be obtained from all participants prior to enrolment. Participant confidentiality will be strictly maintained throughout the study, and all personal and medical information will be handled in accordance with applicable data protection and ethical standards. The study findings will be disseminated through scientific publications, conference presentations, and other appropriate academic platforms.

## Discussion

Depression imposes a substantial psychological, social, and economic burden and remains a leading cause of disability worldwide. Despite advances in conventional treatment, incomplete remission and recurrent symptoms remain common. These limitations warrant exploration of holistic approaches. This study suggests a trans disciplinary framework, involving Ayurveda, Yoga, CBT, and pharmacotherapy in the treatment of neurobiological, cognitive, behavioural, and somatic manifestations of depression. This perspective is in consonance with the current understanding that depression is a multimodal and heterogeneous illness.

Patients with depression are increasingly using complementary and alternative medicine (CAM). Nearly 40% of patients utilized complementary and alternative medicine (CAM), according to a prior study, the majority did not disclose this to their doctors ^[13]^. The potential efficacy of Ayurveda ^[14]^ and Yoga ^[15]^ in the management of depression was reported in research studies. The paucity of evidence on the combined application of Ayurveda and Yoga in depression further underscores the importance of this study in generating evidence for a holistic and patient-centered approach to depressive disorder. The traditional medicine is ingrained in a cultural system and ensures acceptability, compliance and engagement. The studies revealed better patient outcomes with a patient-centric model of care.[16]

If the present study demonstrates clinical benefit, its public-health implications could be considerable. The proposed multimodal, integrative intervention may offer a scalable, culturally appropriate model for strengthening mental health services in resource-limited settings. The findings could support policy initiatives for systematically incorporating Ayurveda and Yoga into existing psychiatric care, thereby bridging traditional and modern medical systems. Such integration would promote patient-centered, holistic treatment and could improve the accessibility, acceptability, and effectiveness of community-based mental-health programs.

## Limitations

Limitations include the open-label design, which can introduce expectation and observer bias; variable individual responses to integrative lifestyle therapies; challenges with long-term adherence and scalability; and limited generalizability beyond the cultural setting of the study site.

## Future Directions

Conduct multicentre RCTs with longer follow-up across diverse populations; include neurobiological markers (cortisol, HRV, cytokines); evaluate digital Yoga/CBT delivery for scalability; assess long-term relapse prevention and remission maintenance.

## Data Availability

No datasets were generated or analysed during the current study. All relevant data from this study will be made available upon study completion.

## Acknowledgment

The authors would like to acknowledge the Director General, Central Council for Research in Ayurvedic Sciences (CCRAS), Ministry of Ayush, Government of India, for the guidance, encouragement, and support extended throughout the development of this study protocol. The authors also extend sincere gratitude to the Director, Central Ayurveda Research Institute (CARI), Kolkata, for providing the necessary institutional support and infrastructure. The authors are also grateful to the Department of Psychiatry, Calcutta National Medical College, Kolkata; the Department of Psychology, University of Calcutta, Kolkata; the Department of Clinical Psychology, Institute of Psychiatry, Kolkata; and Swami Vivekananda Yoga Anusandhana Samsthana (SVYASA), Kolkata, for their academic and technical collaboration in the development of this multimodal study.

## Current Status

The enrollment of the participants is ongoing as per the approved study protocol.

## Author Contributions (CRediT statement)

DS: Conceptualization, Visualization, Methodology, Funding acquisition, Writing – original draft. MM: Conceptualization, Data curation, Methodology. PKR: Conceptualization, Data curation, Methodology. PM: Conceptualization, Methodology, Writing – original draft. NS: Conceptualization, Project administration, Funding acquisition. BCS: Conceptualization, Visualization, Project administration, Funding acquisition, Writing – review & editing. RS: Visualization, Data curation, Funding acquisition, Project administration, Methodology, Writing – original draft, Writing – review & editing. RE: Data curation, Resources, Writing – original draft, Writing – review & editing. RR: Data curation. RA: Funding acquisition, Project administration. GB: Visualization, Funding acquisition. SS, Methodology, Resources, Writing original draft, review & editing. SM: Resources, Writing – review & editing. SP: Resources, Writing – review & editing. AG: Writing – original draft.

